# Extensive mQTLs but limited epigenome-wide associations in maternal blood at gestational duration-associated loci

**DOI:** 10.64898/2026.11.30.26369125

**Authors:** Karin Ytterberg, Xiaoping Wu, Yunsung Lee, Julius Juodakis, Kristine L. Haftorn, Christian M. Page, Siri E. Håberg, Bo Jacobsson, Pol Solé-Navais

## Abstract

Children born preterm (gestational duration < 37 weeks) face an increased risk of mortality, making this condition the leading cause of death among children under five years of age. A previous genome-wide association study observed that the heritability of gestational duration is enriched in genomic regions with high CpG content (i.e., CpG islands). In this study, we explored epigenome-wide associations between gestational duration and maternal blood DNA methylation, and the possible relation between genetics and DNA methylation in gestational duration. By using 2,474 mothers from the Norwegian Mother, Father and Child Cohort study, we identified one epigenome-wide association between maternal blood DNA methylation and gestational duration (cg22337208; beta = 2.73, se = 0.50, *p*-value = 3.79 × 10^-8^). In 2,054 maternal samples, we show that 24 of 27 previously identified gestational duration-associated loci harbour maternal blood DNA methylation quantitative trait loci (QTL). However, DNA methylation in these regions is not enriched in their association with gestational duration. Overall, maternal blood DNA methylation in mid-pregnancy appears to have a limited role in gestational duration despite the many DNA methylation QTLs identified in gestational duration-associated loci. Larger studies may be needed to better characterize the potential contribution of maternal blood DNA methylation to gestational duration, particularly if the underlying effects are small.

## Introduction

The length of a pregnancy at birth, its gestational duration, has lasting consequences for an individual’s health throughout life; the earlier the birth, the greater the adverse health outcomes (1, 2). For example, being born preterm (gestational duration < 37 weeks) is the major cause of death in children under five years of age (*3*). Both genetic and environmental factors explain the variance of gestational duration (4–9). Improved mapping of genes and gene-regulation could pave the way to a better understanding of biological mechanisms related to the timing of birth.

The two largest genome-wide association studies (GWAS) to date have identified 32 loci associated with gestational duration and/or preterm birth using the maternal genome (*10, 11*). Downstream analyses suggested that the heritability of gestational duration is enriched in regions of high Cytosine-phosphate-Guanine dinucleotide (CpG) contents, where methylation possibly occurs (*10*). Previous research suggests that maternal epigenic age may be associated with gestational duration and preterm birth (*12–15*). But the contribution of DNA methylation at specific CpG sites remains unclear (*16–18*), these inconsistencies may partly reflect the relatively small sample sizes of previous studies (n = 22 – 638) and differences in sampling time (including postpartum), limiting statistical power and the generalizability of the findings. The use of different significance thresholds across studies may have contributed to inconsistent findings by affecting the balance between false-positive and false-negative results. Using fetal DNA methylation from cord blood at birth highlighted 13,660 CpGs associated with gestational duration (*19*), indicating a substantially stronger association compared to what is observed using maternal blood. Whether these fetal associations reflect development of the fetus or biological processes related to the pregnancy remains unsolved (*20*). Furthermore, there are indications that genetic effects on gestational duration are stronger in nulliparous mothers (*21*), and that parity is associated with maternal DNA methylation (*22*). This highlights the potential importance of parity in the association between gestational duration and DNA methylation.

We set out to investigate the following questions: is maternal blood DNA methylation involved in regulating gestational duration? Are CpG sites linked to gestational duration-associated variants enriched for associations with gestational duration? Does parity modify the effect of DNA methylation on gestational duration? To investigate these questions, we analysed 2,474 mothers from the Norwegian Mother, Father and Child Cohort Study (MoBa) with available blood DNA methylation measurements in mid pregnancy, of whom 2,054 also had available genetic data. We conducted an epigenome-wide association study (EWAS) of gestational duration, assessed if gestational duration–associated variants are also methylation quantitative trait loci (mQTLs), explored whether DNA methylation mediates the association between the genetics of gestational duration and gestational duration, and performed nulliparity stratified EWASs as well as an EWAS including the interaction between DNA methylation and parity.

## Materials and Methods

### Study population

MoBa recruited approximately 95,200 mothers and 75,200 fathers between 1999 and 2008 across Norway, with a participation rate of 41%, and around 114,500 children were born into the cohort (*23*). Blood samples from the mother and father were taken at ultrasound appointments (17^th^ – 20^th^ weeks) and from most mothers at childbirth, while umbilical cord blood samples from the newborns were collected at birth. Throughout pregnancy and after birth the study participants have been followed via questionnaires and linked to the Medical Birth Register of Norway (*24*). The current study was based on version 12 of the quality-assured data files released for research in 2022. More details about the MoBa cohort are presented elsewhere (*23, 25, 26*).

For this study, two subsamples of MoBa with available DNA methylation array data were used: met004 and met008, hereafter referred to as substudy 1 and substudy 2, respectively. Substudy 1 was created to evaluate potential differences in newborns conceived via Assisted Reproductive Technologies (ART). More specifically, substudy 1 included 992 mother-father-child trios with naturally conceived children, and 978 trios with children conceived through ART. The trios in both conception groups were randomly selected from those meeting the following criteria: a singleton pregnancy resulting in a birth between 2001 and 2009, availability of birth records and the mother’s first MoBa questionnaire completed at approximately 18 weeks of gestation, and DNA sample available (*27*). The other subsample, substudy 2 (n = 1,210 mothers), participants were randomly selected (*28*). Whenever DNA methylation was available from the same mother in both substudies, only the sample from substudy 2 was kept. For substudy 2 three pregnancies conceived via ART were removed.

### Blood-based DNA methylation

Blood samples taken between 17th – 20th weeks of pregnancy were assayed for DNA methylation. Samples from substudy 1 were sent to the Life & Brain Laboratory, Bonn, Germany, in 2019, and samples from substudy 2 were sent to Erasmus University Rotterdam, the Netherlands, in 2021. DNA methylation was measured in both substudies using the Illumina Infinium MethylationEPIC BeadChip. The sample processing, DNA methylation measurement, and quality control procedures used for data cleaning have been described in detail in a previous publication (*27*). Information on CpG location and regulatory regions was extracted from Infinium MethylationEPIC v1.0 B5.

### Estimation of cell-type proportions

Cell-type proportion was estimated using the reference dataset FlowSorted.Blood.EPIC (*29*), which specifies six main cell types in blood (B-cell (Bcell), CD4 + T-cell (CD4T), CD8 + T-cell (CD8T), monocyte (Mono), natural killer cell (NK), and neutrophil (neu)). We used the estimateCellCounts2 function in the FlowSorted.Blood.EPIC R package (*30*) and the Identifying Optimal Libraries (IDOL) probe selection to perform cellular deconvolution and noob preprocessing.

### Gestational duration

Gestational duration is the length of a pregnancy at birth in days. We excluded participants with missing information on gestational duration. Only one pregnancy per mother was included, restricting the analysis to singleton live births with spontaneous onset of birth. The gestational duration estimate is based on ultrasound measurements in the second trimester; if ultrasound-based gestational duration was not available, gestational length was calculated from the last menstrual period. In this cohort approximately 96% of the pregnancies were estimated with ultrasound.

### Epigenome-wide association studies

Three epigenome-wide association studies (EWASs) were performed (substudy 1 with only ART cases, substudy 1 with non-ART cases, and substudy 2). Each EWAS was performed using linear mixed models (the lme function from the nlme R package, version: 3.1-162) (*31, 32*), one model per CpG, to test the association between the maternal CpG methylation and gestational duration. DNA methylation (on the M-value scale) was modelled as the exposure and gestational duration as the outcome. Models were adjusted for: maternal age (years), parity (nulliparous, multiparous), fetal sex registered at birth, smoking (non-smokers, stopped smoking before pregnancy, reported smoking at least part of the pregnancy), Bcell, CD4T, CD8T, Mono, NK, neu, and a random intercept for each plate.

Before running the three separate EWASs, quality control (QC) was performed. Plates with fewer than 5 individuals were removed. CpGs were excluded if the difference between the 90^th^ and 10th percentiles of beta values was < 0.01 (*33*). This step reduces the multiple-testing burden by excluding CpGs with insufficient underlying variability to provide informative associations. The non-variable blood CpGs were removed in the three different datasets, respectively. Consequently, CpGs excluded from any one of the three EWAS were also excluded from the meta-EWAS described below. Individual DNA methylation M-values more than 5 median absolute deviations from the median at a given CpG site were removed.

### Meta-analyses of the epigenome-wide association studies

The results from the three EWASs were meta-analysed using an inverse-variance weighting model without between-study heterogeneity (fixed effect model) (using the rma function from the metafor R package, version: 4.0-0) (*34*). In the meta-analysis, only CpG sites remaining in all three subgroups were kept. We considered DNA methylation in a specific CpG site as significantly associated with gestational duration after Bonferroni correction for the total number of CpG sites meta-analysed (*p*-value < 0.05/total number of CpG sites tested; for 646,651 CpG sites, the *p*-value threshold was set at 7.732 × 10^-8^).

As a sensitivity analysis, parity was excluded as a covariate in the models to assess whether the results were influenced by the correlation between parity and maternal age.

### Genotyping array QC and lead SNPs selection

In this study, 2,054 mothers had genotyping data available from the MoBaPsychGen pipeline (*35*). MoBaPsychGen has in total genotyping data from 207,569 unique MoBa individuals of European ancestry (76,577 children, 53,358 fathers, and 77,634 mothers) and 6,981,748 single nucleotide polymorphisms (SNPs) that passed the MoBaPsychGen QC pipeline. Genotyping, pre-imputation QC, phasing, imputation, and post-imputation QC have previously been described in full elsewhere (*36*).

For some analyses (described below), we extracted SNPs previously associated with gestational duration or preterm birth (raw *p*-value < 5×10^−8^) (*10, 11*). Some of the previously identified variants did not pass quality control or were not part of the imputation panel for MoBaPsychGen. For the missing top SNPs, the linkage disequilibrium (LD) pattern of each genomic region (+/− 550 000 base pairs (bp)) was explored using the Ldassoc Tool from Ldlink (*37*). If a variant within the genomic region had an r^2^ > 0.55 to the missing top SNP, this SNP was used as a proxy (the largest r2 was selected). This relatively low threshold was chosen to maximize SNP inclusion. After searching for proxies, there were still five top SNPs missing (rs17713682, rs151143987, rs192808132, rs5991030, and rs5930554). The final set of included SNPs are listed in Supplementary Table 1.

### Associations between gestational duration–associated genetic variants and maternal blood DNA methylation

We assessed whether top SNPs previously associated with gestational duration or preterm birth had an effect on DNA methylation. Although mQTL data from maternal blood during pregnancy are available (*38*), our study sample is, to our knowledge, larger than those used in previously published pregnancy mQTL studies. In addition, the timing of blood collection differs: samples in our study were collected at 17–20 weeks of gestation, whereas the available mQTL data were collected throughout pregnancy, at an average of 25 weeks of gestation (SD 9 weeks) (*39*). Therefore, in-sample mQTL analyses of the genomic regions of interest were preferable.

All available CpG sites within ±1.5 Mb were extracted for the top SNPs available in MoBaPsychGen (a total of 26,681 tests, and 25,404 unique CpG sites). None of the gestational duration-associated genetic variants were located at any CpG site available in our data. The closest genetic variant was 82 bp from the corresponding CpG site, and therefore also outside the 50 bp long EPIC probe-binding sequence. Thus, the observed associations are unlikely to reflect direct measurement of genotype rather than DNA methylation (*40*). For each SNP, a linear regression was run for each CpG ± 1.5 Mb in each of the three cohorts. The dosage (hard-coded genotypes) of the SNP was the exposure, and the DNA methylation level (M-value) was the outcome. The additional covariates were the same as the covariates in the EWAS. Each regression was run separately in each subgroup (substudy 1 with only ART cases, substudy 1 with non-ART cases, and substudy 2) and then meta-analysed (fixed effect inverse-variance weighting meta-analysis, rma function from the metafor R package, version: 4.0-0 (*34*)). The significance threshold was set the same as in the meta EWAS (*p*-value < 7.732 × 10^-8^). In the present analysis, 26,681 tests were performed, which would correspond to a less stringent Bonferroni-corrected threshold. We nevertheless retained the meta-EWAS significance threshold to ensure consistency with the original analysis resulting in a more conservative criterion for statistical significance.

Furthermore, a region-stratified quantile-quantile plot (Q-Q plot) based on the meta-analysis EWAS results was generated to assess potential enrichment of associations with gestational duration in specific genomic regions. The stratification included CpG sites where there was a significant association between the SNP and DNA methylation levels (609 out of 646,279 probes), or CpG sites available ±1.5 Mbp of maternal SNPs previously associated with gestational duration or preterm birth (25,406 out of 646,279 probes). If the genetic variants act through DNA methylation, the Q-Q plot will show larger inflation (thus larger enrichment (*41*)) in the stratified Q-Q plot compared to the Q-Q plot including all CpGs.

To further investigate the associated CpG sites, we performed colocalization analysis to assess whether mQTL and GWAS association signals shared a common causal variant using the coloc.abf function from R package coloc (version 5.2.3)(*42*). This Bayesian approach evaluates whether association signals for two traits within a genomic region arise from shared or distinct causal variants, assuming at most one causal variant per trait in the region. We conducted a GWAS on gestational duration in MoBa (MoBaPsychGen) and to avoid sample overlap, GWAS summary statistics were generated after excluding individuals included in the DNA methylation dataset. For each selected CpG sites (CpGs with a significant mQTL), SNPs within a ±1.5 Mb window centered on the CpG position were extracted from both the mQTL and GWAS summary statistics. Colocalization analysis was conducted using default prior probabilities (p1 = 1 × 10⁻⁴, p2 = 1 × 10⁻⁴, and p12 = 1 × 10⁻⁵). Loci were considered to colocalize if the posterior probability of a shared causal variant (PP.H4) exceeded 0.8.

### Gestational duration polygenic score and maternal DNA blood methylation

To generate a polygenic score (PGS) for gestational duration, we used the same GWAS summary statistics as for the colocalization described above.. Mothers from the substudies were excluded from the GWAS to ensure independence between the training and target datasets (avoid overfitting). The analysis was restricted to individuals of European ancestry. Eligible pregnancies were singleton live births with gestational durations between 154 and 310 days. Pregnancies affected by known fetal congenital anomalies were excluded. To minimize bias due to relatedness, only unrelated individuals (up to second-degree relatives) were included in the analysis. The GWAS was performed using REGENIE (version 4.1.1), with adjustment for fetal sex, maternal age, maternal age squared (age²), genotype batch, use of assisted reproductive technology, nulliparity, and the first 10 genetic principal components to account for population stratification.

The resulting GWAS summary statistics (without the two substudies with methylation information) were subsequently used as input for PRS-CS v1.1.0 (*19*), which applies a Bayesian continuous shrinkage prior to estimate posterior SNP effect sizes based on the LD reference panel of European ancestry from the 1000 Genomes Project. A similar PGS using MoBaPsychGen, including both substudies, has been previously derived and is available at PGS Catalog (Polygenic Score ID: <u>PGS012573</u> (*21*). PGS were then calculated in the target datasets (substudy 1 and substudy 2) as the weighted sum of hard-called genotypes using the PRS-CS posterior effect estimates (bigsnpr R package (*43*), version: 1.12.21). Before PGS were calculated missing genotypes were imputed. Alleles were harmonized between the summary statistics and target genotypes, and ambiguous strand SNPs were removed where necessary. Scores were standardized to have mean 0 and standard deviation of 1 prior to downstream analyses and used in mediation analysis described below.

### Mediation analysis

Given the relatively small sample size, we did not assess mediation of DNA methylation between the top SNPs and gestational duration (the SNPs were identified in GWAS with an almost 100-fold larger sample size). Instead, the mediation analysis aimed to identify methylation sites that could mediate the association between the PGS of gestational duration and gestational duration (Figure 1). All available CpGs were screened for potential mediator effects using the Baron and Kenny approach (*44*), assuming no interaction between PGS and DNA methylation in their effects on gestational duration. By using linear mixed models, to be a potential mediation, the following was required: 1) PGS is significantly associated with DNA methylation (β_2_ in Eq. 2, Figure 1), 2) DNA methylation level is significantly associated with gestational duration while accounting for PGS (β_4_ in Eq. 3, Figure 1), and 3) the effect estimate for the association between PGS and gestational duration is larger before adjustment for DNA methylation than after adjustment for DNA methylation (β_1_ (Eq. 1, Figure 1) > β_3_ (Eq. 3, Figure 1)). If these three conditions are met, the methylation site is a likely candidate as a mediator in the association between PGS and gestational duration. Then the indirect effect can be calculated as Eq. 4 in Figure 1, and the proportion mediated as Eq.5 in Figure 1. Before running the regression, low variance CpGs and methylation M-value more than 5 median absolute deviations were removed (the same preprocessing as described for the EWAS). CpGs meeting criterion 1) (the effect estimate of the PGS is significant) were subsequently tested for criterion 2) (the effect estimate of the DNA methylation level is significant after adjustment for PGS), and CpGs meeting criterion 2) were then tested for criterion 3) (effect estimate of the PGS is larger than the PGS effect estimate after adjustment for DNA methylation level). The necessary estimates in Eqs. 1–3 were obtained separately in the three subgroups (substudy 1 ART cases, substudy 1 non-ART cases, and substudy 2). The subgroup-specific estimates were then meta-analysed, and CpGs were evaluated sequentially according to criteria 1) – 3) described above.

**Figure 1.**
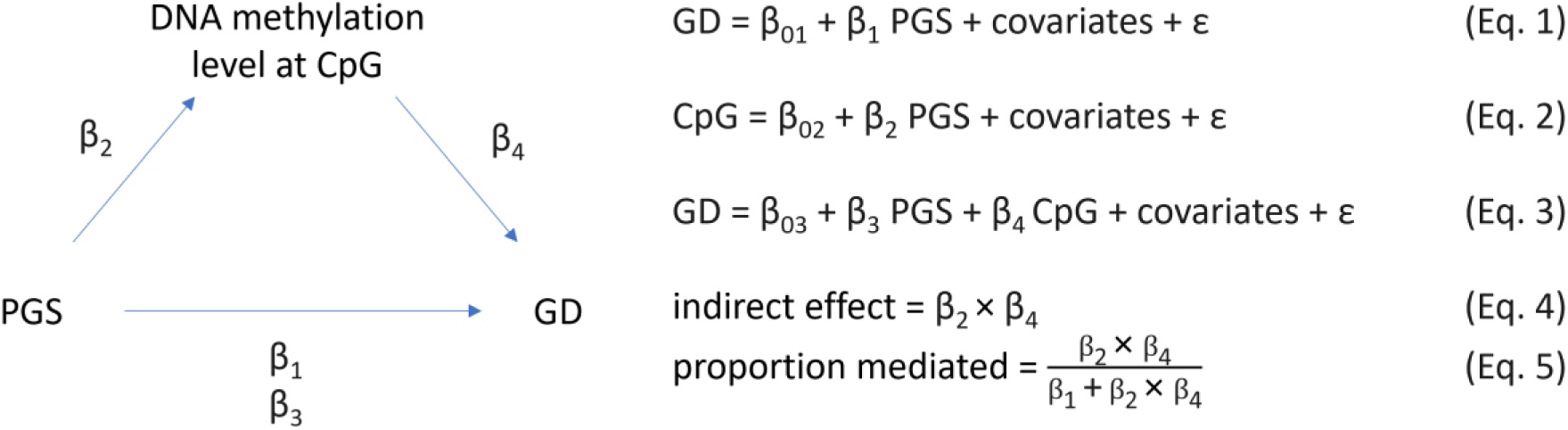
The mediation model to the left is based on equations (Eqs.) 1 – 3. The outcome is gestational duration (GD), the exposure is a polygenic score of gestational duration (PGS) and the mediator is DNA methylation at a CpG site. For a significant mediator, the indirect effect and proportion mediated can be calculated with Eq. 4 and Eq. 5.

The additional covariates in the regression models were the same as the covariates in the EWAS. Significance was defined using a Bonferroni-corrected threshold, the same as in the meta EWAS (p-value < 7.732 × 10^-8^).

### Nulliparity stratified EWASs

To explore if parity interacts with DNA methylation levels on gestational duration, stratified EWASs by nulliparity were performed. The EWASs and meta-EWASs (fixed effect inverse-variance weighting meta-analysis) were conducted as the main EWAS described above, with the exception that the sample was stratified by parity (nulliparity and multiparity) and the models did not adjust for parity.

### DNA methylation (M-value) ×nulliparity EWAS

Potential interactions between parity and DNA methylation were also evaluated by performing EWASs that included an interaction term between DNA methylation (M-values) and nulliparity. Separate analyses were conducted in the three subgroups: substudy 1 ART, substudy 1 non-ART, and the substudy 2 cohort. Cohort-specific estimates were subsequently combined using inverse-variance weighted fixed-effects meta-analysis. These EWASs and the meta-analysis were performed using the same analytical approach as the primary EWAS, with the addition of the DNA methylation × nulliparity interaction term.

### Ethical approval

Informed consent was obtained from the study participants. The study was approved by the administrative board of the Norwegian Mother, Father and Child Cohort Study, which is led by the Norwegian Institute of Public Health. MoBa is regulated by the Norwegian Health Registry Act. The establishment of MoBa and initial data collection was based on a license from the Norwegian Data Protection Agency and approval from The Regional Committee for Medical Research Ethics. The current study was approved by The Norwegian Regional Committee for Medical and Health Research Ethics (#21532 and #2015/2425) and by the Swedish Ethical Review Authority (Dnr #2025-03908-02).

### Data availability

Due to sensitive information, access to individual level data requires an application to the administrative board of the Norwegian Mother, Father and Child Cohort Study, conditioned on an approved ethical application. The results from the main findings generated in this study are provided in the results section or the Supplementary Material. The code will be made available upon publication.

## Results

### Cohort characteristics

This study aims to explore the role of maternal blood DNA methylation in gestational duration and the possible relation between maternal genetics and DNA methylation in gestational duration. The two substudies of MoBa (substudy 1 and substudy 2) with available methylation levels in maternal blood were included in the analysis, resulting in a total of 2,474 mothers. Women conceiving with ART in substudy 1 had a larger median maternal age, were more likely to be nulliparous, and smoked less during pregnancy compared to women not conceiving with ART (Table 1). ART cases and non-ART cases were analysed separately in substudy 1. For the mothers in substudy 2, the NK cell proportion was slightly lower compared to the substudy 1 mothers.

**Table 1.**
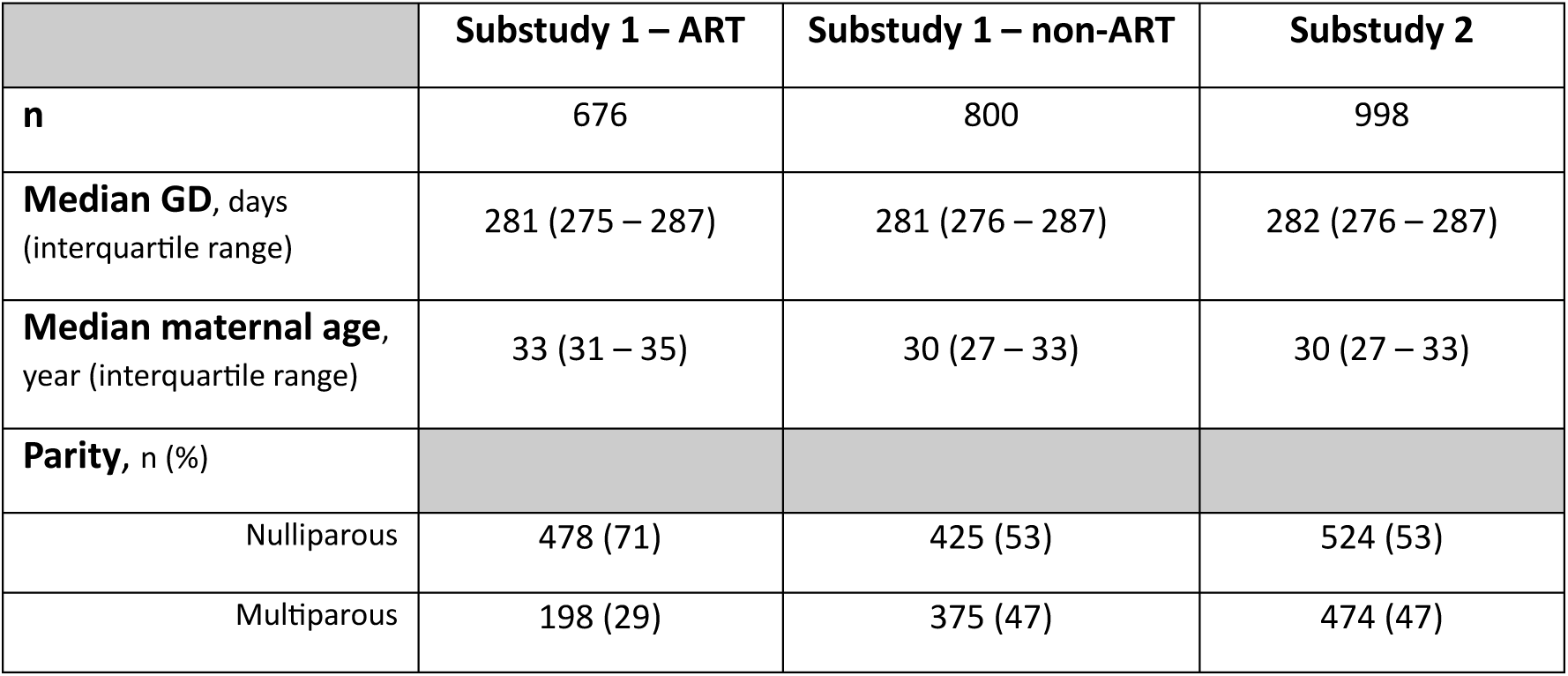
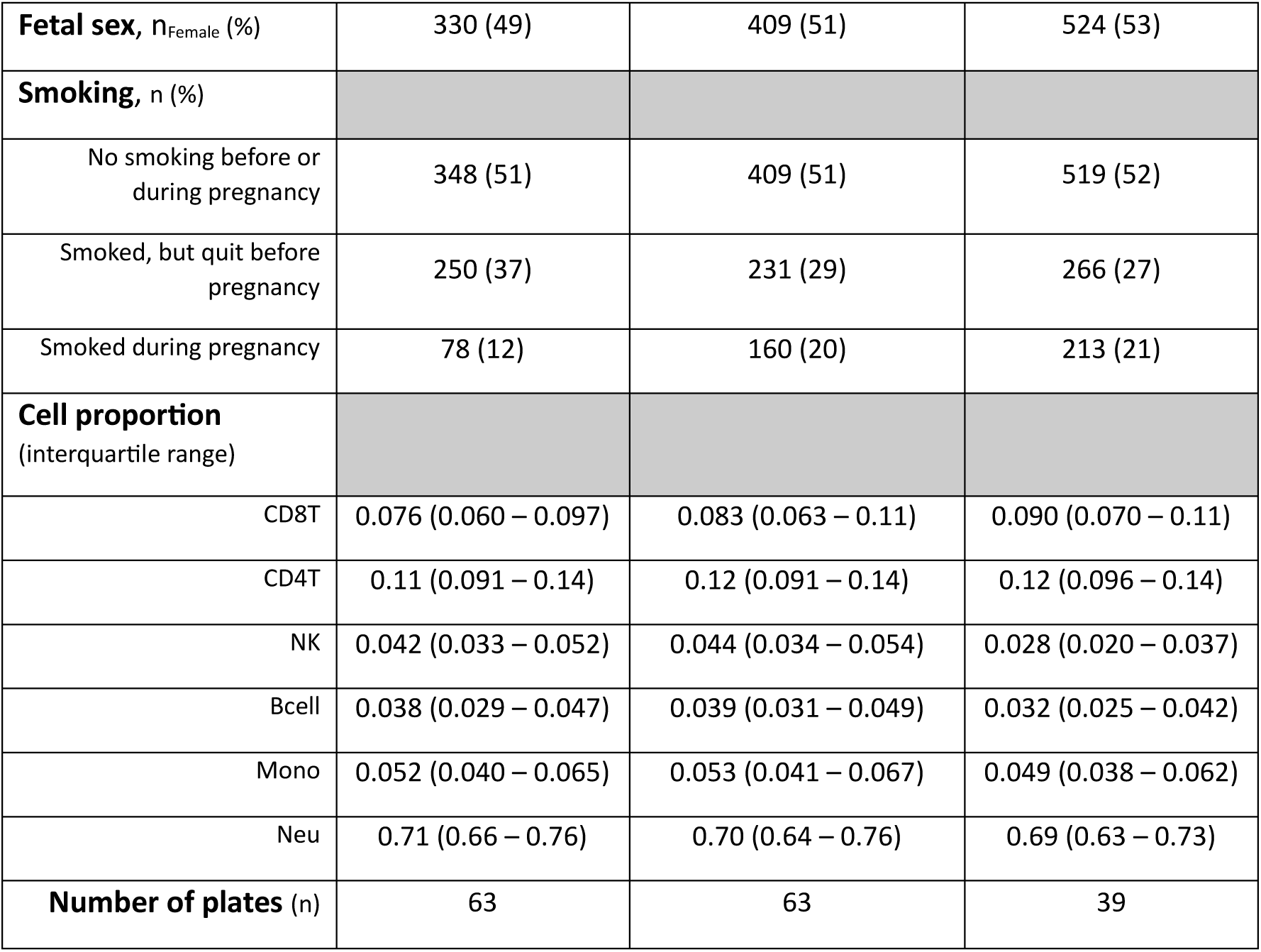
– Baseline characteristics of 2,474 mothers included in both substudies.

|  | **Substudy 1 – ART** | **Substudy 1 – non-ART** | **Substudy 2** |
|---|---|---|---|
| **n** | 676 | 800 | 998 |
| **Median GD**, days (interquartile range) | 281 (275 – 287) | 281 (276 – 287) | 282 (276 – 287) |
| **Median maternal age**, year (interquartile range) | 33 (31 – 35) | 30 (27 – 33) | 30 (27 – 33) |
| **Parity**, n (%) |  |  |  |
| Nulliparous | 478 (71) | 425 (53) | 524 (53) |
| Multiparous | 198 (29) | 375 (47) | 474 (47) |
| **Fetal sex**, n<sub>Female</sub> (%) | 330 (49) | 409 (51) | 524 (53) |
| **Smoking**, n (%) |  |  |  |
| No smoking before or during pregnancy | 348 (51) | 409 (51) | 519 (52) |
| Smoked, but quit before pregnancy | 250 (37) | 231 (29) | 266 (27) |
| Smoked during pregnancy | 78 (12) | 160 (20) | 213 (21) |
| **Cell proportion** (interquartile range) |  |  |  |
| CD8T | 0.076 (0.060 – 0.097) | 0.083 (0.063 – 0.11) | 0.090 (0.070 – 0.11) |
| CD4T | 0.11 (0.091 – 0.14) | 0.12 (0.091 – 0.14) | 0.12 (0.096 – 0.14) |
| NK | 0.042 (0.033 – 0.052) | 0.044 (0.034 – 0.054) | 0.028 (0.020 – 0.037) |
| Bcell | 0.038 (0.029 – 0.047) | 0.039 (0.031 – 0.049) | 0.032 (0.025 – 0.042) |
| Mono | 0.052 (0.040 – 0.065) | 0.053 (0.041 – 0.067) | 0.049 (0.038 – 0.062) |
| Neu | 0.71 (0.66 – 0.76) | 0.70 (0.64 – 0.76) | 0.69 (0.63 – 0.73) |
| **Number of plates** (n) | 63 | 63 | 39 |

### Epigenome-wide associations highlights one CpG associated with gestational duration

We conducted an EWAS of gestational duration in the three cohorts and meta-analysed the results via fixed effects inverse-variance weighted meta-analysis in 2,474 women. We observed no sign of test statistics inflation (λ =1.2, Supplementary Figure 1). Of the 646,651 CpG sites passing QC filters, only DNA methylation level at cg22337208 reached the Bonferroni-corrected significance threshold (effect size = 2.73 days/M-value, se = 0.50 days/M-value, I^2^ = 0, *p*-value = 3.79 × 10^-8^) (Figure 2, Supplementary Figure 2, Supplementary Table 2). The interquartile range of DNA methylation M-values at cg22337208 was 0.54, corresponding to an estimated 1.47-day difference in gestational duration between individuals at the 25th and 75th percentiles of DNA methylation. The CpG cg22337208 is located within the body of *TNS2,* and is expressed in many different tissues, including reproductive tissue (*45, data for TNS2 available from* https://www.proteinatlas.org/ENSG00000111077-TNS2/tissue*, accessed [2026-09-18]*). A sensitivity EWAS model without parity as a covariate confirmed the association between cg22337208 and gestational duration (Supplementary Table 2, Supplementary Figures 3 – 4).

**Figure 2.**
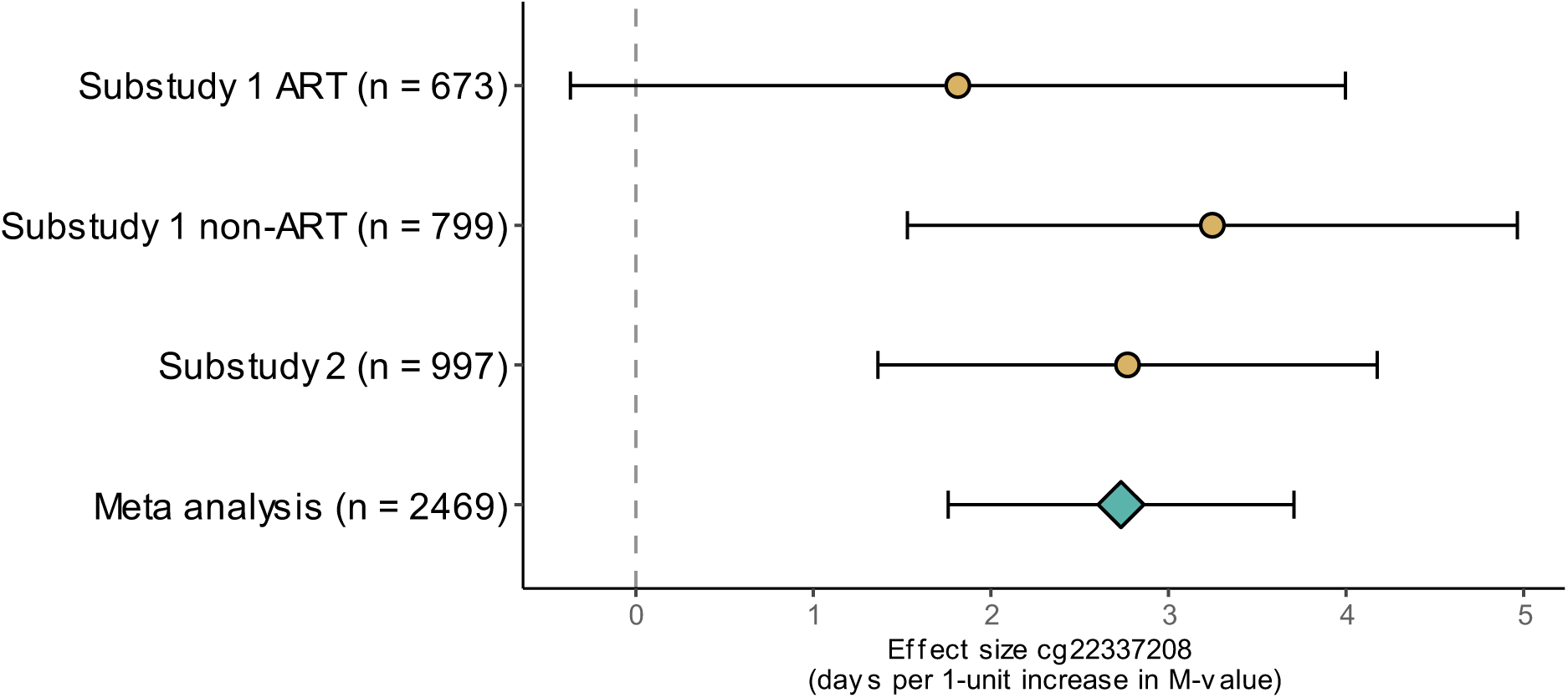
Forest plots showing the association between DNA methylation at cg22337208 (M-value) and gestational duration (days). Circles represent the effect size in days per 1 unit increase in M-value for each cohort, and error bars are the 95% confidence interval. The diamond represents the pooled estimate from the fixed-effects inverse-variance weighted meta-analysis (also in days per 1 unit increase in M-value). Sample size for each cohort and meta-analysis are provided in parentheses following the cohort names.

We also attempted to replicate the associations of six previously identified and replicated CpGs with spontaneous preterm birth or gestational duration (*17, 18*). None were associated with gestational duration in our samples, which is at least 8.2 times larger than the discovery cohort, using Bonferroni corrected threshold for the six CpGs tested (lowest *p*-value = 0.21) (Supplementary Table 2).

### Gestational duration–associated variants are associated with DNA methylation likely without downstream effects on gestational duration

In our previous work, we observed that the heritability of gestational duration was enriched in genomic regions annotated for CpG content and DNA methylation (where DNA methylation annotations originated from only blood mQTLs, specifically from Mono, neu and CD4T blood cells) (*10, 46*). While we observed no evidence for a substantial role of maternal blood DNA methylation on gestational duration, we wanted to confirm this previous enrichment. For each SNP previously associated with gestational duration or preterm birth, we conducted linear regression analyses for all CpG sites within ±1.5 Mb of the gestational duration-associated SNPs, treating the SNPs as the exposure and CpG methylation levels as the outcome. In total, the association was tested for 26,681 SNP-CpG combinations in the three subgroups (median CpG number of CpGs per SNP = 1,016). We identified a total of 610 mQTLs (609 unique CpGs) reaching the significant threshold (*p*-value < 7.732 × 10^-8^) after meta-analysis (Figure 3A, Supplementary Table 3). A large proportion of top SNPs had a significant association with at least one CpG (24 of 27 SNPs tested; genetic variants near *GNAQ*, *HAND2* and *COL27A1* had no significant mQTLs), with a median proportion of significant CpG-SNP associations per SNP of 1.5% (Supplementary Table 4).

**Figure 3.**
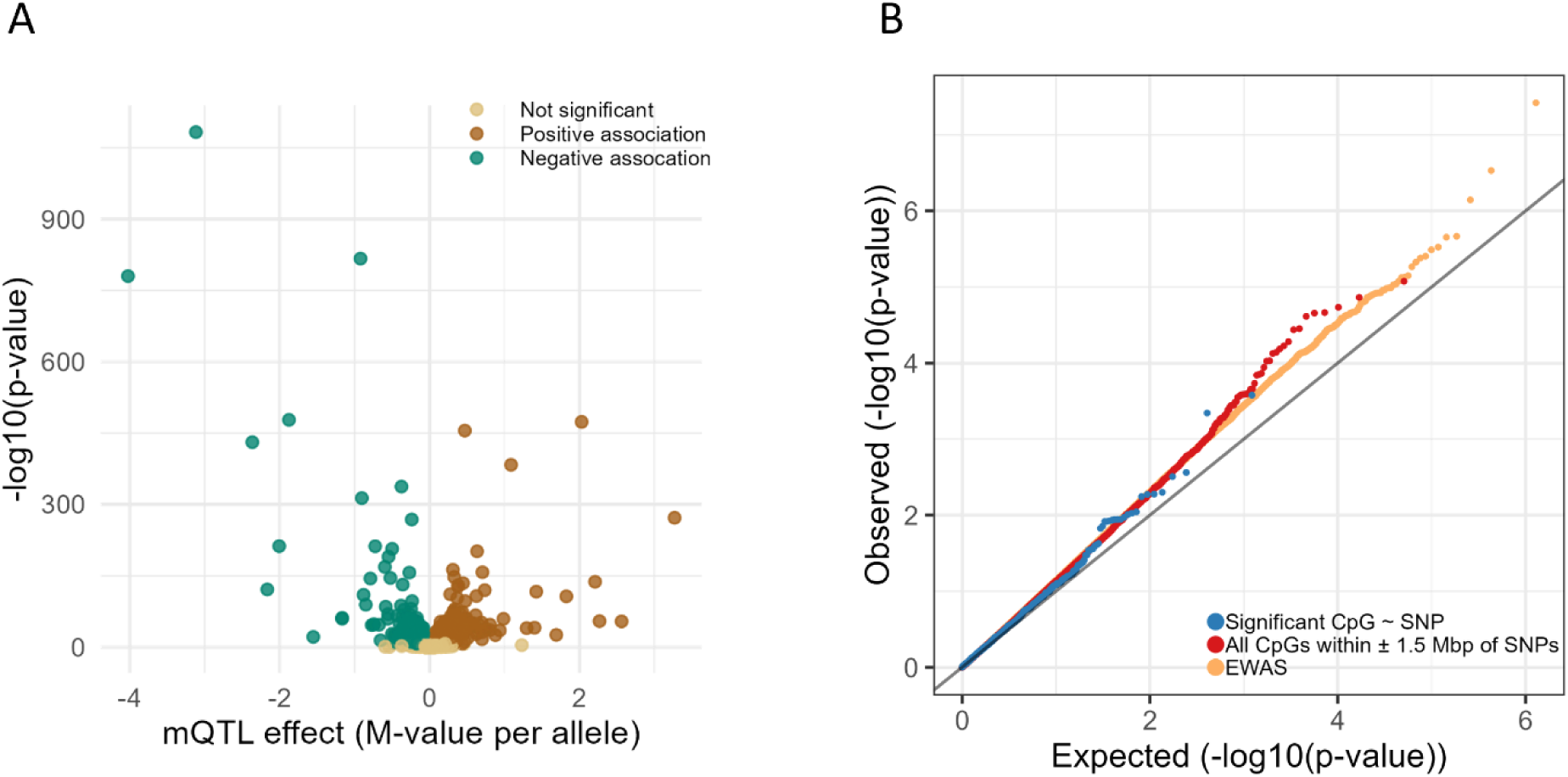
The distribution of the effect sizes from the gestational duration–associated genetic variants associated with DNA methylation is pictured in the (**A**) volcano plot, where the *y*-axis illustrates the −log10 *p*-value and the *x*-axis the effect size (M-value per allele). Any CpG available within ± 1.5Mbp from the genetic variants was included. The dark brown and the dark green dots represent the significant associations below *p*-value threshold of 7.732 × 10^-8^ with a negative and positive effect, respectively. The (**B**) Q-Q plot for all CpGs (orange), CpG sites available within ±1.5Mbp of maternal SNPs previously associated with gestational duration or preterm birth (red, 25,406 out of 646,279 probes), and CpG sites with a significant association between SNP dosage of previously associated with gestational duration or preterm birth and DNA methylation level (blue, 609 out of 646,279 probes). The *x*-axis represents the expected *p*-value, and the *y*-axis represents the observed *p*-value (on a –log10 scale).

Since we could verify that most of the genetic variants previously associated with gestational duration or preterm birth are associated with DNA methylation levels, we wanted to explore if these regions had an enrichment of associations in the EWAS. All CpG sites with a significant association between SNPs and DNA methylation level or available within ±1.5 Mbp of maternal SNPs previously associated with gestational duration or preterm birth were extracted. Q-Q plots of EWAS *p*-values for these regions were generated and compared with the Q-Q plot derived from the full set of CpG sites analysed in the EWAS. Since there was no large inflation in the CpGs around the genetic variants compared to all CpGs in the EWAS (Figure 3B, λ_EWAS_ = 1.20, λ_All CpGs around selected genetic variants (±1.5Mbp)_ = 1.18, λ_CpGs from the 610 significant SNP-CpG paris_= 1.13), we suggest that the enrichment previously observed (*10*) reflect broader genetic regulatory effects on DNA methylation rather than a specific enrichment of DNA methylation associations with gestational duration. Even if further research is needed to investigate this possibility, colocalization analyses provided evidence for distinct causal variants between mQTL and gestational duration GWAS signals for 46% of the tested pairs (PP.H3 > 0.8), while only a limited number supported shared causal variants (PP.H4 > 0.8, 45 out of the 609 CpGs) (Supplementary Table 4). Of the 45 CpG sites sharing a causal variant with the gestational duration GWAS, the CpG site with the lowest p-value in the EWAS was cg21695167 (p-value = 0.005), which did not pass the Bonferroni-corrected threshold for the number of colocalizing loci.

### Limited evidence that polygenic effects on gestational duration are mediated through DNA methylation

Since DNA methylation patterns can be influenced by genetic factors, we explored whether methylation sites could be mediating the association between the PGS of gestational duration and gestational duration (*26*). However, given that only one CpG site was associated with gestational duration, expectations to find that DNA methylation acts as a mediator were low. For each CpG, we fitted the mediation model. The association PGS-CpG (criteria 1, Eq. 2 in Figure 1) was not significant for any CpG (*p*-value threshold < 7.732 × 10^-8^, Supplementary Figure 5).

Additionally, we assessed the significant mQTLs near all CpG sites within ±1.5 Mb of gestational duration-associated SNPs in a mediation analysis. The mQTLs met criterion 1 in the mediation analysis, with SNP dosage (hard-coded genotypes) as the exposure instead of the PGS (criterion 1: a significant association between SNP dosage and DNA methylation level). To pass the second criterion, DNA methylation level needed to be associated with gestational duration while accounting for SNP dosage. None of the CpGs in the CpG-SNP combinations reached the significance threshold (*p*-value < 7.732 × 10^-8^) (Supplementary Table 6).

### No evidence that associations between DNA methylation and gestational duration differ by parity

A previous study has shown that the genetic effect on gestational duration is stronger in nulliparous mothers (*21*). Given that genetic variants previously associated with gestational duration or preterm birth were associated with DNA methylation levels, whereas DNA methylation itself showed little evidence of association with gestational duration, we investigated whether parity modifies the relationship between DNA methylation and gestational duration. Stratifying the EWAS on gestational duration based on nulliparous women (n=1,427) and multiparous women (n=1,047) resulted in no significant associations at Bonferroni-corrected threshold (Supplementary Figure 6).

An EWAS in the whole population including an interaction term between parity and DNA methylation resulted in no significant interaction (1.3×10^-6^ lowest *p*-value), including the CpG significantly associated with gestational duration in the present study (cg22337208, *p*-value = 0.93) (Supplementary Figure 7).

## Discussion

In this study, we investigated epigenome-wide associations between maternal blood DNA methylation and gestational duration, as well as the relationship between the maternal genetics of gestational duration and maternal DNA methylation during pregnancy. Overall, our findings provide limited mechanistic evidence for a role of maternal blood DNA methylation on gestational duration. Specifically, we found: 1) limited evidence of epigenome-wide associations between gestational duration and maternal blood DNA methylation with one associated CpG site (cg22337208), 2) gestational duration–associated variants may act as DNA methylation QTLs without a downstream effect on gestational duration, and 3) there was no evidence of modification effects by parity on DNA methylation.

We observed pervasive DNA methylation QTLs among the gestational duration-associated loci. However, inspection of the Q–Q plots indicated no greater inflation among CpGs with significant DNA methylation QTLs compared with all CpGs included in the EWAS. This, together with the colocalization might indicate that blood DNA methylation has broad regulatory effects. This finding highlights that mQTLs associated with an outcome of interest might not necessarily functionally be involved through DNA methylation in the underlying biological mechanisms of that trait. It is, however, important to note that GWASs are more robust, where EWASs and DNA methylation are highly impacted by sample selection and confounding, which could be a reason of limited evidence of genetic variants being functionally involved through methylation. An alternative explanation is that, although the DNA methylation QTLs may be shared across tissues, the relationship between DNA methylation at these CpGs and gestational duration may be tissue-specific and therefore not detectable in blood. However, blood is an accessible, non-invasive tissue, allowing the collection of thousands of samples.

We did not replicate previous associations between DNA methylation and either preterm birth or gestational duration in this study. The small sample sizes of the previous, as well as differences in population characteristics, could explain the limited generalizability. Differences in the timing of blood sampling may also contribute to the lack of replication. Hong *et al.* (*17*)(n =300) collected the blood samples after birth, while in this study the blood samples were taken during pregnancy. Jude *et al.* (*18*)(n =22) collected blood both early (10 – 19 weeks) and later (22-29 weeks) in pregnancy and found more CpGs associated with gestational duration earlier in pregnancy. Since blood samples in the present study were collected at 17–19 weeks of gestation, more than one significant CpG could have been expected, given the higher number of associated CpGs reported in previous studies (*17, 18*).

The CpG cg22337208 reaching the significance threshold in the gestational duration EWAS is located within the body of *TNS2.* In a genome-wide association study, *TNS2* is the suggested gene candidate for a locus associated with the risk of preeclampsia or other maternal hypertensive disorders during pregnancy (*47*). Based on available literature, this study links mutations of *TNS2* to kidney damage (*47*). Note, even if the CpG is located in a gene related to another pregnancy outcome, the specific CpG remains poorly characterized, limiting conclusions regarding its functional relevance.

EWAS in cord blood using substudy1 and another sub cohort from MoBa not included in this study (met001) resulted in 13,660 CpGs associated with gestational duration (n = 953) (15). Specific CpG positions are correlated between maternal blood DNA methylation and cord blood DNA methylation (*48*). Even with only a weak correlation of DNA methylation between mothers and children, we would expect a proportion of the 13,660 CpGs that were significantly associated with gestational duration in fetal samples to be significant also in maternal samples. Especially since this study partly included mothers of the children in the fetal study (substudy 1). This would argue that the fetal associations reflect developmental differences resulting from longer or shorter gestation.

One limitation of this study was that blood was available only at one time point during pregnancy. We therefore need to assume that the methylation status at mid-pregnancy influences gestational duration or that the methylation levels are stable from mid-pregnancy until birth. Studies with relatively small sample sizes (n = 10 – 22), but with multiple maternal blood samples during pregnancy, have shown that some CpGs change their methylation levels during pregnancy (*18, 49*), even while adjusting for differences in cell type composition (*18*). However, most methylation levels seem to be stable throughout pregnancy. The limited evidence of associations between maternal DNA methylation and gestational duration could be caused by low power; however, this study is by far the largest conducted today in terms of DNA methylation and gestational duration. Further studies on individuals of diverse ancestries are required. Although MoBa is a carefully phenotyped cohort, the one substudy included in this study were established to address a different primary research question, and the results in this study may be influenced by sample selection. Strengths of our study are the use of the larger sample size, same DNA methylation array platform across both substudies, consistent QC procedures across batches, and genetic information being available for most of the samples.

To conclude, with the available sample size, we find limited evidence of associations between maternal blood DNA methylation in mid pregnancy and gestational duration, but strong and pervasive DNA methylation QTLs at gestational duration-associated loci. Our findings suggest that the observed DNA methylation QTLs may reflect broader regulatory effects of these genetic variants rather than a specific mechanism contributing to variation in gestational duration. More generally, this observation indicates that DNA methylation QTLs for an outcome of interest may not necessarily indicate a functional role of DNA methylation in the biological mechanisms underlying that trait.

