## Supplemental Figures for "Extensive mQTLs but limited epigenome-wide associations in maternal blood at gestational duration-associated loci"

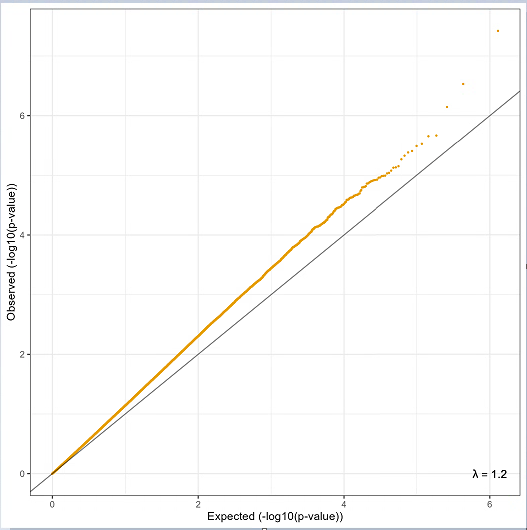

**Supplementary Figure 1.** The QQ-plots shown for meta EWAS of gestational duration using maternal blood (main model). The lambda genomic control (bottom right in figure) demonstrates little inflation.

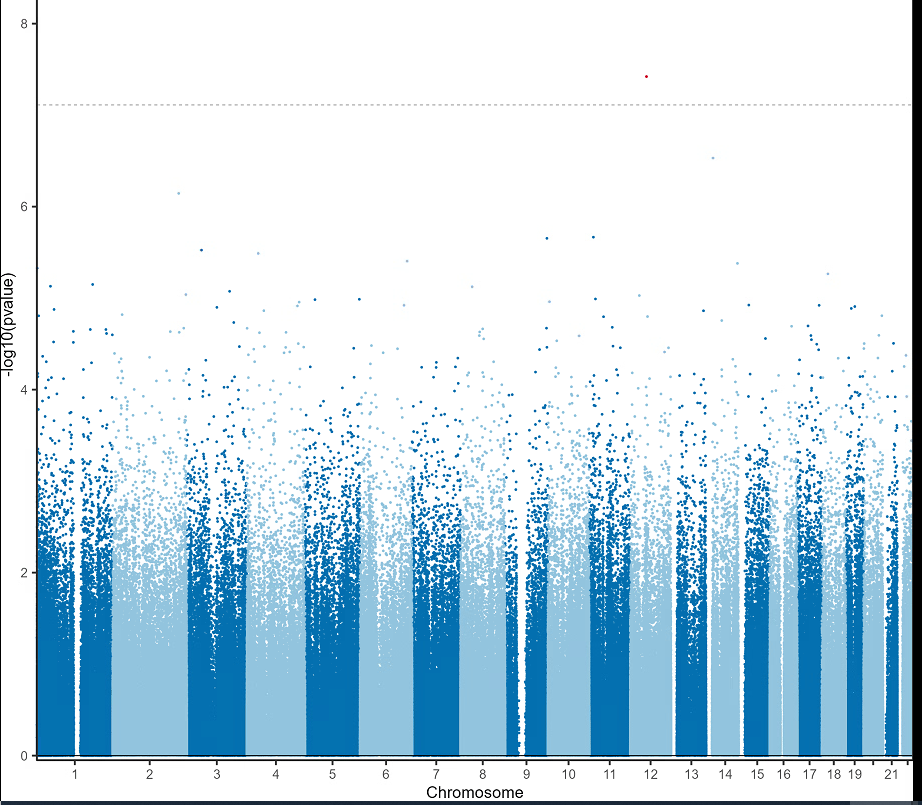

**Supplementary Figure 2.** EWAS of gestational duration adjusted for the estimated cell-type proportions, maternal age, parity, fetal sex registered at birth, smoking and array plate. The y-axis represents the −log10 p values. The x-axis represents the chromosome position. The dashed grey line denotes the Bonferroni-corrected genome-wide significance threshold (p < 7.732 × 10-8), and CpG sites reaching the significance threshold are colored in red.

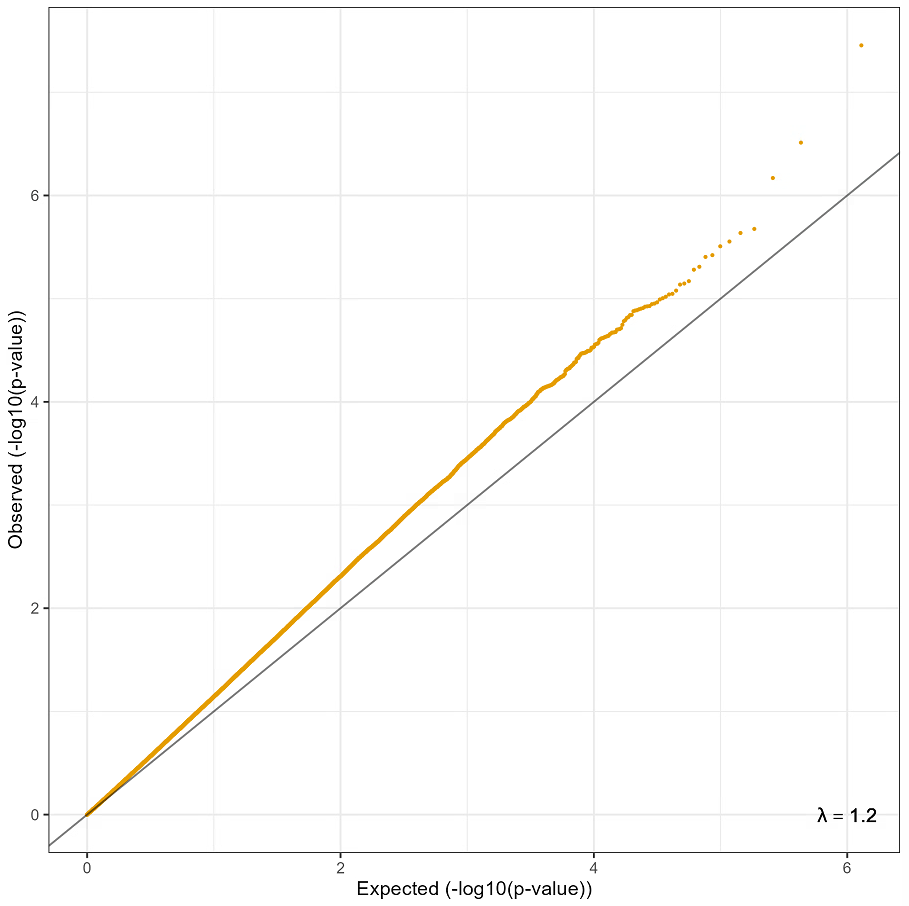

**Supplementary Figure 3.** The QQ-plots shown for meta EWAS of gestational duration using maternal blood (sensitivity model, remove parity as covariate). The lambda genomic control (bottom right in figure) demonstrates little inflation.

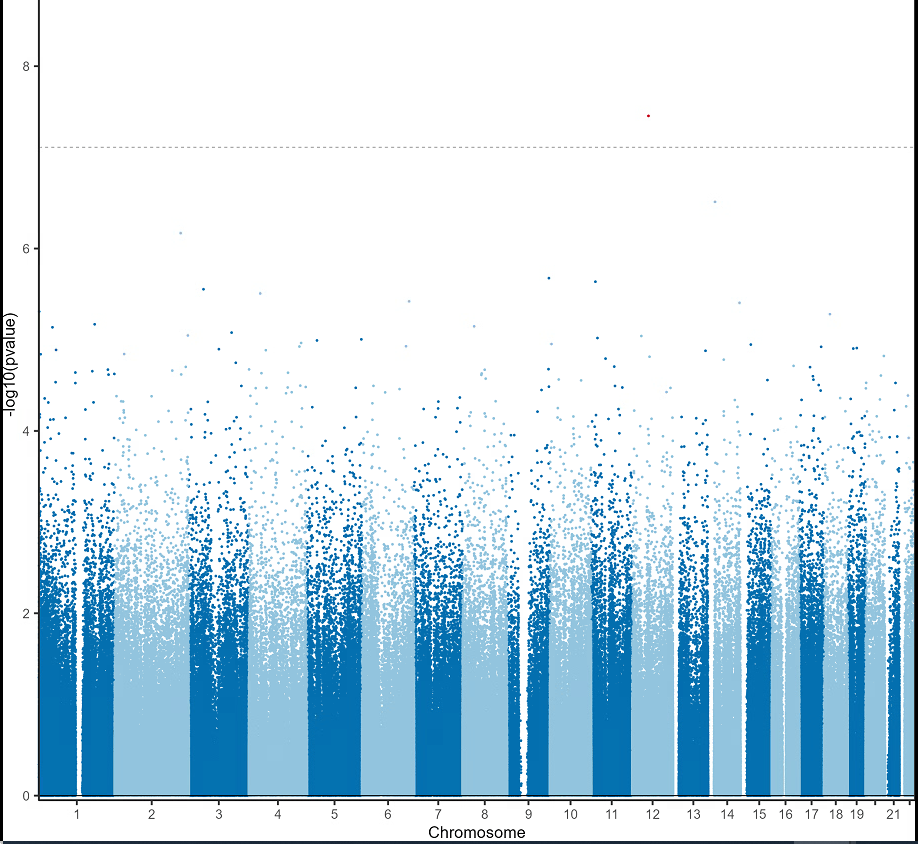

**Supplementary Figure 4.** EWAS of gestational duration on maternal blood (sensitivity model, remove parity as covariate). The y-axis represents the −log10 p values. The x-axis represents the chromosome position. The dashed grey line denotes the Bonferroni-corrected genome-wide significance threshold (p < 7.732 × 10^-8^), and CpG sites reaching the significance threshold are colored in red.

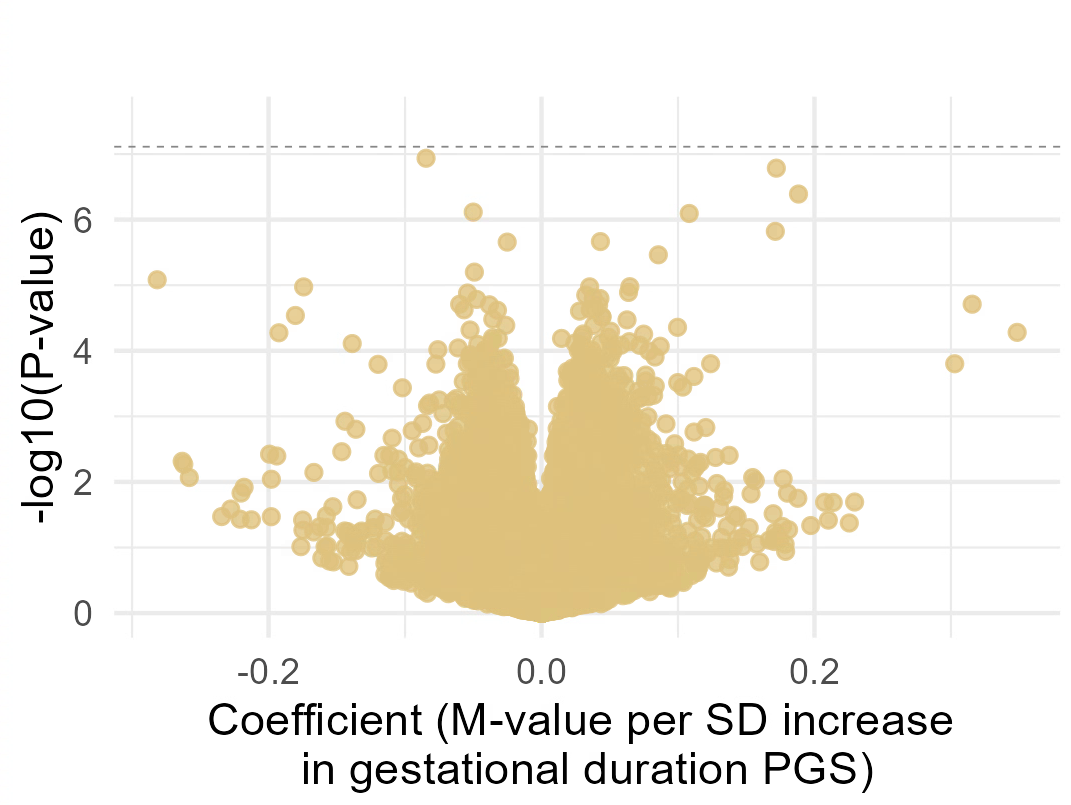

**Supplementary Figure 5.** Volcano plot of the association between the polygenic score of gestational duration and DNA methylation level (M-value). The y-axis illustrates the −log10 *p*-value, and the x-axis illustrates the effect size (M-value per SD increase in gestational duration PGS).  The dashed line is the significance threshold of *p*-value 7.732 × 10^-8^.

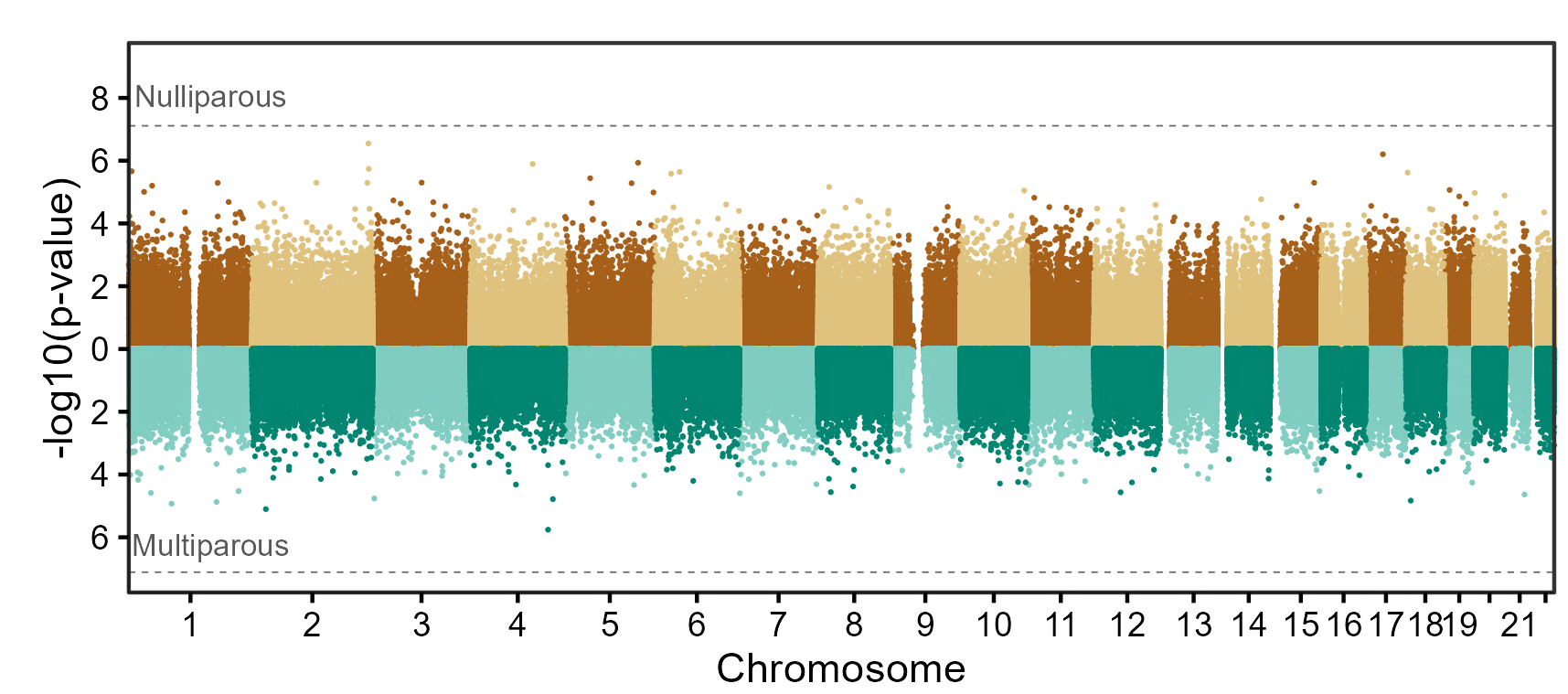

**Supplementary Figure 6.** Miami plot of nulliparous EWAS (top) and multiparous EWAS (bottom). The EWASs investigated the association between DNA-methylation (M-value, maternal blood) and gestational duration (days). The y-axis represents the −log10 p values. The x-axis represents the chromosome position. The dashed grey line denotes the Bonferroni-corrected significance threshold (*p*-value < 7.732 × 10^-8^).

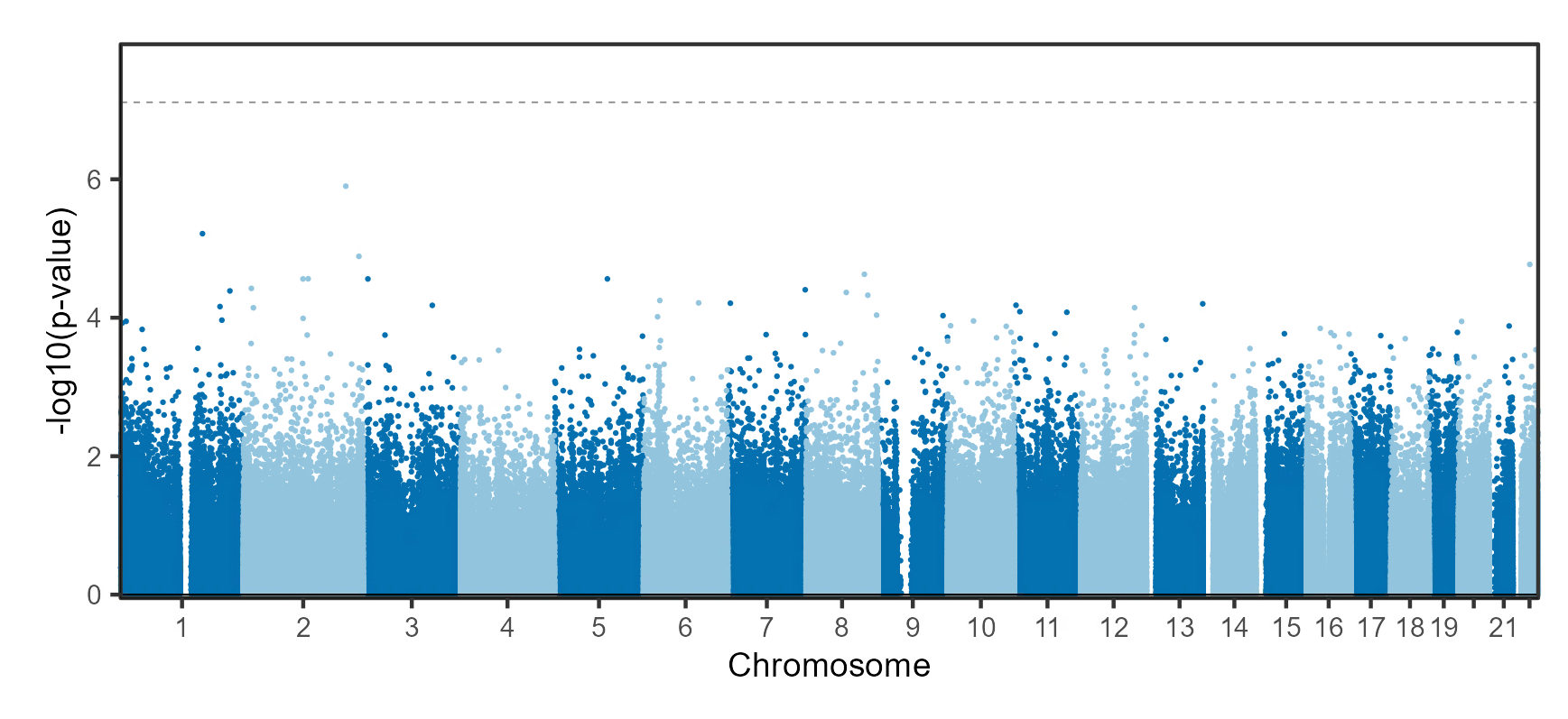

**Supplementary Figure 7.** Manhattan plot of DNA methylation (M-value, maternal blood) x nulliparity EWAS gestational duration (days). The y-axis represents the −log10 interaction p-values. The x-axis represents the chromosome position. The dashed grey line denotes the Bonferroni-corrected significance threshold (*p*-value < 7.732 × 10^-8^).
